# More than Memory: Characterising Long-Term Health Conditions in the Oxford Brain Health Clinic

**DOI:** 10.64898/2026.12.17.26370134

**Authors:** Grace Gillis, Jasmine Blane, Sarah Fynes-Clinton, Inga Farafontova, Dansheela Makan, Lola Martos, Vanessa Raymont, Sana Suri, OBHC Team, Ludovica Griffanti, Clare E Mackay

## Abstract

**INTRODUCTION:** Multimorbidity – the co-occurrence of two or more long-term conditions (LTCs) – is associated with dementia risk. We have previously shown that the type and timing of multimorbidity affect future dementia risk. Here we investigate how these same patterns are distributed and impact presentation in a memory clinic population.

**METHODS:** We extracted data on 40 LTCs from electronic health records for 254 patients attending the Oxford Brain Health Clinic (OBHC). We characterised multimorbidity using three approaches: LTC counts, body-system involvement, and clusters derived from 21,128 UK Biobank participants. We examined associations with cognition (ACE-III scores), frailty (Clinical Frailty Scale), and depressive symptoms (PHQ-9 scores) at clinic entry using linear and ordinal regression, adjusting for age, sex, and education.

**RESULTS:** Multimorbidity was recorded in 79.5% of patients. Patients were mapped to five UK Biobank-derived clusters: mental health, cardiometabolic, eye, neurovascular, and mixed. Higher LTC count was associated with greater frailty (OR=1.15, p=0.013) and slightly higher PHQ-9 scores (β=0.35; p=0.039). No statistically significant association was observed with ACE-III scores (β=0.81; p=0.055). Other associations with body systems or clusters were minimal.

**DISCUSSION:** UK Biobank-derived clustering can be applied to describe multimorbidity patterns in memory clinic patients. Despite clear evidence for the impact of multimorbidity on dementia risk, our results suggest that by the time a patient presents in memory clinic, there are minimal/weak associations between diagnosis-based multimorbidity patterns and clinical presentations. A fuller understanding of patients’ health needs may require information about how conditions are experienced and treated, alongside diagnostic histories.

## 1 Background

Multimorbidity, commonly defined as the co-occurrence of two or more long-term health conditions (LTCs), is associated with poorer health outcomes, including increased healthcare utilisation, reduced quality of life, and greater risk of future dementia.^1^ The number of LTCs has been associated with dementia risk in a dose-dependent manner.^2^ The types and combinations of conditions may also matter: psychiatric and cardiometabolic conditions, in particular, have been associated with dementia risk.^3–5^ Emerging evidence further suggests that the timing of LTC accumulation across the lifespan may influence these associations.^6^ Together, these findings suggest that dementia risk may relate not only to the overall burden of multimorbidity, but also to its composition and timing.

Multimorbidity can be characterised in several ways, each offering a different perspective on patients’ health. A simple count of LTCs summarises overall burden but does not distinguish between the conditions or combinations experienced by individuals. Grouping conditions by body system shows which domains are affected while remaining straightforward to interpret.^3,5,7,8^ By contrast, data-driven clustering methods, commonly used in research,^4,6,9,10^ can identify patterns of co-occurring conditions that may span multiple systems, but this can come at the cost of simple interpretability. Therefore, these approaches provide complementary views of multimorbidity.

Most evidence linking multimorbidity to future dementia risk comes from population-based cohorts such as the UK Biobank. Its relevance within memory-service populations is less well understood. Evaluating frailty and depressive symptoms alongside cognition offers a broader view of patients’ clinical presentation and day-to-day experience. Nevertheless, it remains unclear whether LTC burden and patterns help contextualise these features when patients present to memory clinic services.

This study aimed to characterise the prevalence, accumulation, and patterns of LTCs among patients attending the Oxford Brain Health Clinic, and to examine their associations with clinical measures. We assessed multimorbidity in three ways: by overall LTC burden, body-system involvement, and data-driven patterns identified in the UK Biobank and applied to the OBHC. For each approach, we examined associations with cognition, frailty, and depressive symptoms at the point of memory clinic assessment.

## 2 Methods

### 2.1 Study populations

The Oxford Brain Health Clinic (OBHC) is a clinical-research service embedded within NHS memory services in Oxfordshire, UK.^11^ Patients referred to participating memory clinics may attend the OBHC as part of their routine care pathway if they are suitable for MRI. The assessment includes MRI, cognitive testing, informant interviews, and collection of demographic and lifestyle information, alongside opportunities to participate in research. More than 90% of attendees consent to the use of their clinical data for research, supporting broad representation of patients attending local memory services. The cohort is clinically heterogeneous, including patients subsequently diagnosed with dementia, mild cognitive impairment, or no dementia-related diagnosis. As of October 2026, usable long-term condition (LTC) data were available for 254 patients.

UK Biobank (UKB) is a population-based cohort that recruited more than 500,000 people aged 40–69 years across the UK between 2006 and 2010.^12^ For this study, we included participants aged 65 years or older and without dementia at their imaging visit (N=42,735). UKB was used to derive multimorbidity clusters; associations between multimorbidity and clinical outcomes were examined only in the OBHC cohort.

### 2.2 Long-term condition ascertainment

For OBHC patients who consented to research, LTCs were manually extracted from linked primary and secondary care records accessed through Oxford Health NHS Foundation Trust electronic health record systems (Rio and CareNotes). Where linked records were unavailable, information was extracted from GP referral letters. Conditions were recorded as present or absent, and the earliest documented diagnosis date was recorded where available. ICD-10-coded diagnoses were unavailable, but the extraction framework covered 50 LTCs or LTC classes grouped by body system (Table A.1).

In UKB, LTCs were identified from hospital episode statistics, primary care records where available, and death records, using ICD-10 and READ codes following Patel et al. (2025). The earliest recorded diagnosis date was retained for each condition; code lists are available at https://github.com/graciegillis/OBHC_multimorbidity.

The OBHC and UKB definitions were harmonised to support comparison. This involved aggregating related diagnoses, extracting conditions from free-text records, or modifying UKB definitions. Conditions unique to either cohort were excluded. Because OBHC diagnoses were derived from routinely collected clinical records rather than ICD-10-coded datasets, complete one-to-one mapping between cohorts was not always possible. The final dataset included 40 LTCs across 12 body systems (Figure A.1; Table A.2 and A.3). For both cohorts, an LTC contributed to pre-scan measures only when its recorded diagnosis date was on or before the imaging visit. Diagnoses without a date were excluded from these measures.

### 2.3 Multimorbidity measures

Overall LTC burden was defined as the number of conditions recorded before the OBHC assessment, with each condition counted once. Body-system involvement was coded as present when a participant had at least one LTC in that system. Individual LTC prevalence and age at first recorded diagnosis were used to describe prevalence and accumulation over the lifespan.

We applied the clustering approach described in our previous work^6^ to derive population-based multimorbidity clusters. Multiple correspondence analysis (MCA) was applied to the binary LTC data for UKB participants with at least two LTCs (N=21,128). The 15 MCA dimensions with eigenvalues above the mean were retained. K-means clustering was performed for solutions of three to ten clusters; the selected solution was based on silhouette values, consistency with previous work, and clinical interpretability. UKB participants with zero or one LTC formed a separate reference group. In keeping with the original study,^6^ we also identified five multimorbidity clusters, labelled according to their patterns of overrepresented LTCs: mental health, cardiometabolic, neurovascular, eye, and mixed (Figure 1). LTCs could be overrepresented in multiple clusters simultaneously, but each participant was assigned to only one cluster.

**Figure 1.**
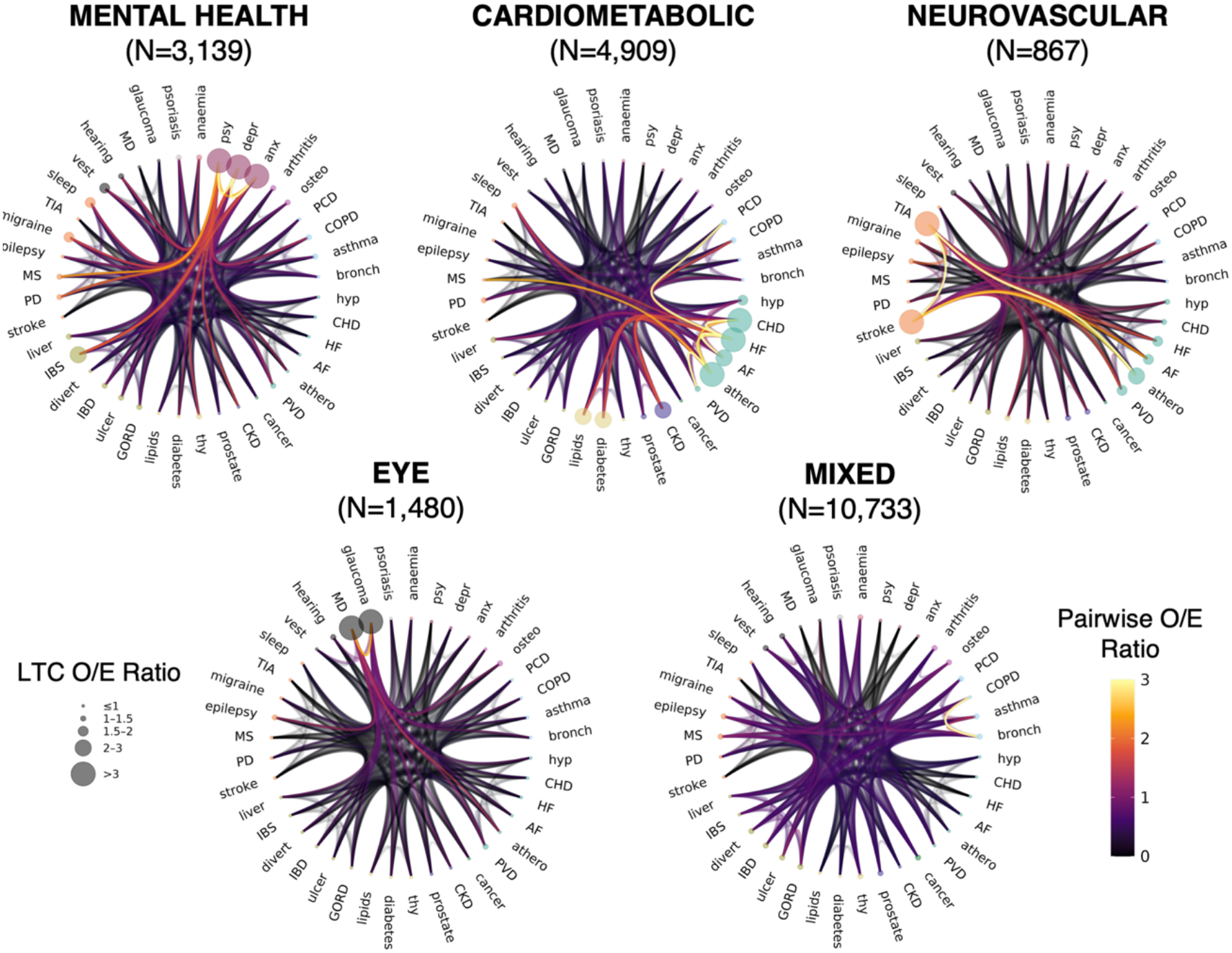
Chord diagrams of UKB-derived multimorbidity clusters. The sizes of the dots around the circle edge correspond to the observed-to-expected (O/E) ratio for that LTC within that cluster, while the colour of the line connecting the dots represents the observed-to-expected co-occurrence ratio for pairs of LTCs, relative to expectations derived from the full clustering sample (capped at 3 for illustration purposes). Clusters were named based on the overrepresented LTCs in each cluster. LTCs can be overrepresented in multiple clusters simultaneously, but each participant is assigned to only one cluster.

We used the UKB-fitted MCA model to project the LTC profiles of OBHC patients with at least two LTCs (N=202) into the same coordinate system as the UKB participants. We then used the UKB-fitted k-means model to assign each OBHC patient to a cluster. We calculated silhouette values for OBHC patients and compared their distribution visually with that of UKB participants to assess whether cluster separation was broadly similar in the independent sample.

### 2.4 Clinical phenotypes and covariates

At the OBHC visit, clinical assessments were conducted by an assistant psychologist or a research assistant. Overall cognition was measured using the Addenbrooke’s Cognitive Examination III (ACE-III; range 0–100, with higher scores indicating better performance across domains of memory, attention, language, fluency, and visuospatial skills), frailty using the Clinical Frailty Scale (CFS; range 1–9, with higher scores indicating greater frailty), and depressive symptoms using the Patient Health Questionnaire-9 (PHQ-9; range 0–27, with higher scores indicating more symptoms). Models adjusted for age at assessment, sex, and years of full-time education. Other measures, including BMI, dementia-related diagnosis, and APOE ε4 carrier status, were summarised descriptively.

### 2.5 Statistical analyses

For descriptive comparisons, patients were grouped as having 0–1 LTCs or multimorbidity (≥2 LTCs). Patients with multimorbidity were further divided into lower- and higher-burden groups using the median LTC count within this group.

Associations between multimorbidity and each clinical outcome were examined using separate models adjusted for age at assessment, sex, and years of education. LTC count was modelled continuously, and body-system involvement was modelled as a binary exposure indicating the presence of at least one LTC in that system. Cluster membership was modelled categorically, with the 0–1 LTC group as the reference. ACE-III and PHQ-9 scores were analysed using linear regression with HC3-robust standard errors; coefficients represent adjusted mean differences. CFS was analysed using ordinal logistic regression, with common odds ratios representing the odds of being in a higher frailty category. Estimates are reported with 95% confidence intervals. For body-system analyses, p-values were adjusted within each outcome using the Benjamini–Hochberg procedure. Adjusted omnibus associations between cluster membership and outcomes were assessed using HC3-robust Wald F tests for ACE-III and PHQ-9, and likelihood-ratio tests comparing nested cumulative-link models for frailty. Pairwise contrasts comparing each cluster with the 0–1 LTC reference group were adjusted using the Holm procedure.

Sensitivity analyses assessed model assumptions and the impact of influential observations. These included excluding influential observations from linear models; fitting partial proportional-odds models for CFS where the proportional-odds assumption was not met; combining CFS categories 6 and 7; adding a quadratic age term to the LTC-count cognition model; and analysing PHQ-9 using negative-binomial regression with a log link. Full model diagnostics and sensitivity analyses are described in Table B.1.

### 2.6 Patient and public involvement

The OBHC patient and public advisory group held a workshop on LTCs and brain health. Four contributors took part: one carer, one former carer, and two with extensive professional/voluntary experience in dementia; two also had lived experience of multiple LTCs. The group discussed experiences of multimorbidity, research priorities, ways to measure multimorbidity, and outcomes that matter to patients. Their insights helped us interpret the study findings and consider implications for future research.

### 2.7 Ethics

The OBHC Research Database was reviewed and approved by the South Central—Oxford C research ethics committee (25/SC/0058). The UKB study received ethical approval from the Northwest Multi-Centre Research Ethics Committee (MREC). All participants provided their informed written consent.

## 3 Results

### 3.1 OBHC sample characteristics

The analysis included 254 OBHC patients (mean age 77.8 years, SD 6.0; 53.9% female). Patients had a mean of 3.2 LTCs recorded before assessment (range 0–10; Figure 2A), and 79.5% had multimorbidity (≥2 LTCs). Clinical and demographic characteristics are summarised in Table 1.

**Figure 2.**
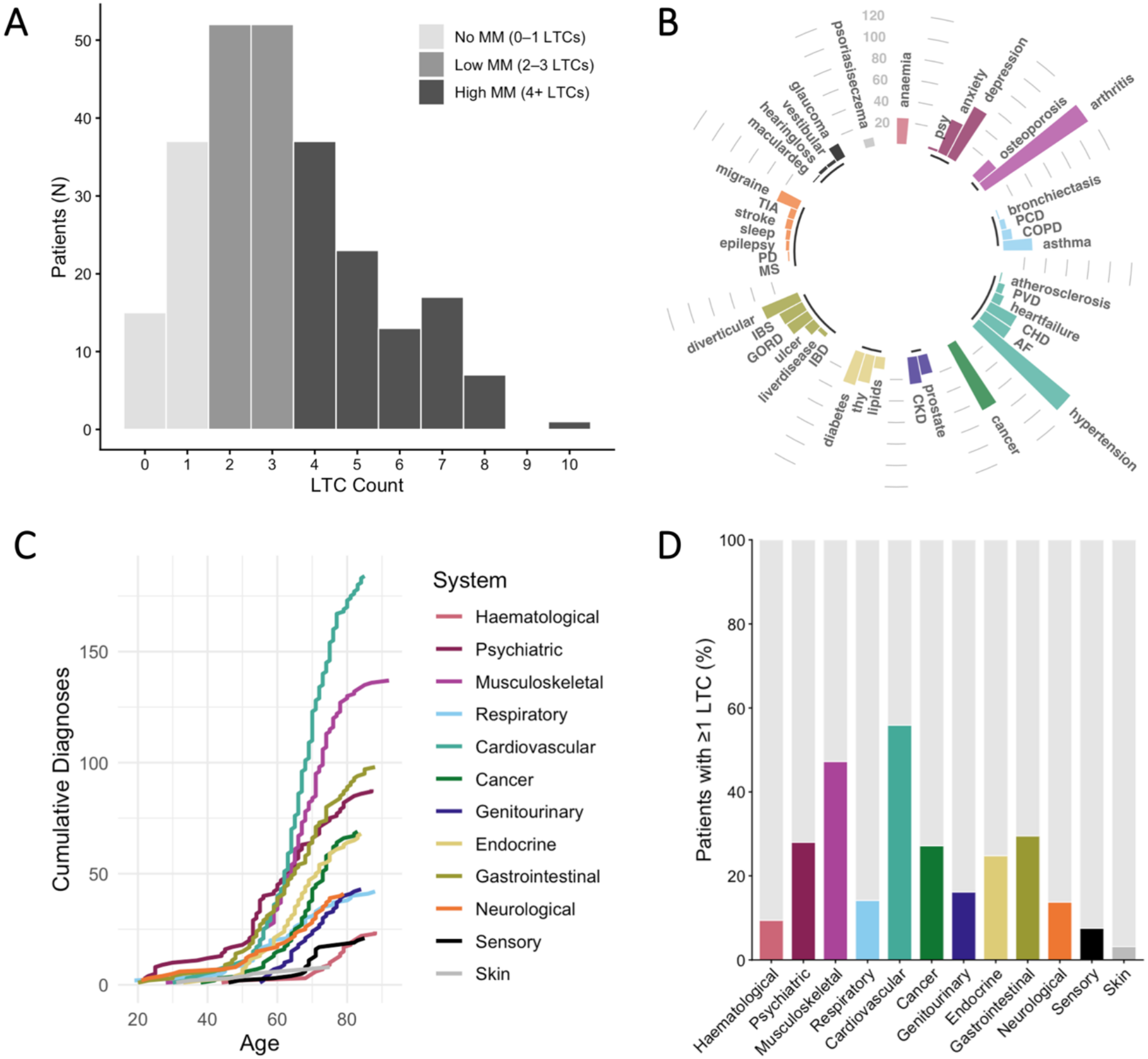
Prevalence of LTCs in the OBHC. A) Distribution of LTC counts in OBHC patients, coloured based on the groups shown in Table 1. B) LTCs are grouped according to body system, clockwise starting from the top: pink, haematological; raspberry, psychiatric; plum, musculoskeletal; blue, respiratory; teal, cardiovascular; forest green, cancer; indigo, genitourinary; yellow, endocrine; olive green, gastrointestinal; orange, neurological; black, sensory; grey, skin. C) Accumulation of LTCs, grouped according to body system, across adulthood for OBHC patients. D) Proportions of OBHC patients with at least one LTC within each of the 12 body systems.

**Table 1.** Characteristics of the OBHC analysis sample. MM, multimorbidity; LTCs, long-term conditions; SD, standard deviation; ACE-III, Addenbrooke’s Cognitive Examination III; CFS, Clinical Frailty Scale; PHQ-9, Patient Health Questionnaire-9; MCI, mild cognitive impairment; DRD, dementia-related diagnosis; BMI, body mass index; APOE, Apolipoprotein E.

| **Characteristic** | **Total (N=254)** | **No MM<br>(0–1 LTCs; N=52)** | **Low MM<br>(2–3 LTCs; N=104)** | **High MM<br>(4+ LTCs; N=98)** |
|---|---|---|---|---|
| **Age, Years (SD)** | 77.8 (6.0) | 76.0 (6.4) | 78.5 (6.4) | 78.1 (5.2) |
| **Female, N (%)** | 137 (53.9%) | 29 (55.8%) | 52 (50.0%) | 56 (57.1%) |
| **Education, Years (SD)** | 13.4 (3.6) [N=231] | 13.4 (2.7) [N=47] | 13.8 (3.9) [N=94] | 12.9 (3.6) [N=90] |
| **ACE-III, 0–100 (SD)** | 74.9 (16.6) [N=243] | 73.1 (18.1) [N=51] | 74.9 (17.8) [N=100] | 75.8 (14.3) [N=92] |
| **CFS, 1–9 (SD)** | 2.9 (1.3) [N=252] | 2.7 (1.1) [N=52] | 2.8 (1.3) [N=102] | 3.2 (1.3) [N=98] |
| **PHQ-9 Score, 0–27 (SD)** | 5.2 (5.3) [N=245] | 4.6 (5.5) [N=51] | 5.0 (5.3) [N=99] | 5.6 (5.2) [N=95] |
| **Diagnosis, N (%)** | [N=228] | [N=48] | [N=88] | [N=92] |
| *Dementia* | 114 (50.0%) | 27 (56.2%) | 43 (48.9%) | 44 (47.8%) |
| *MCI* | 53 (23.2%) | 9 (18.8%) | 21 (23.9%) | 23 (25.0%) |
| *No DRD* | 61 (26.8%) | 12 (25.0%) | 24 (27.3%) | 25 (27.2%) |
| **BMI (SD)** | 25.4 (4.6) [N=232] | 24.5 (3.4) [N=46] | 25.3 (4.8) [N=95] | 26.1 (5.0) [N=91] |
| **APOE ε4 Status, N (%)** | [N=163] | [N=34] | [N=64] | [N=65] |
| *Non-Carrier* | 85 (52.1%) | 15 (44.1%) | 29 (45.3%) | 41 (63.1%) |
| *Carrier* | 78 (47.9%) | 19 (55.9%) | 35 (54.7%) | 24 (36.9%) |

### 3.2 LTC prevalence and accumulation

Of the 939 recorded diagnoses across the 40 harmonised LTCs, 17 (1.8%) had no diagnosis date and were excluded from the analyses. Arthritis (116/254, 45.7%) and hypertension (111/254, 43.7%) were the most prevalent conditions overall (Figure 2B). Psychiatric LTCs (anxiety, depression, and psychotic disorders) were the most prevalent recorded diagnoses during early adulthood and showed a stepwise increase during patients’ 50s (Figure 2C). The number of recorded cardiovascular and musculoskeletal diagnoses increased most markedly during mid- to late-life, becoming the first and second most prevalent groups of LTCs at memory clinic presentation (Figure 2D). Sex-stratified accumulation is shown in Figure C.1.

### 3.3 Patterns of co-occurring LTCs

The 202 OBHC patients who had at least two LTCs were assigned to the UKB-derived multimorbidity clusters: mixed (N=84, 41.6%), mental health (N=60, 29.7%), cardiometabolic (N=34, 16.8%), eye (N=14, 6.9%), and neurovascular (N=10, 5.0%). As in UKB, some LTCs were overrepresented in more than one cluster, but patients’ overall LTC profiles generally reflected their assigned cluster labels. Within each cluster, patients shared common LTCs but still varied in their total disease burden and in the combinations of comorbid LTCs they experienced (Figure 3). For example, all patients in the neurovascular cluster had a neurological condition, and 70% also had a cardiovascular condition. All patients assigned to the cardiometabolic cluster had a cardiovascular condition and more than half also had an endocrine LTC. Cardiometabolic and musculoskeletal conditions were common across all clusters, reflecting their high prevalence in the OBHC cohort. Gastrointestinal conditions were most prevalent in the mental health cluster, consistent with the profile observed in UKB. Silhouette values assessing the cluster fit are shown in Figure C.2, and cluster characteristics are summarised in Table C.1.

**Figure 3.**
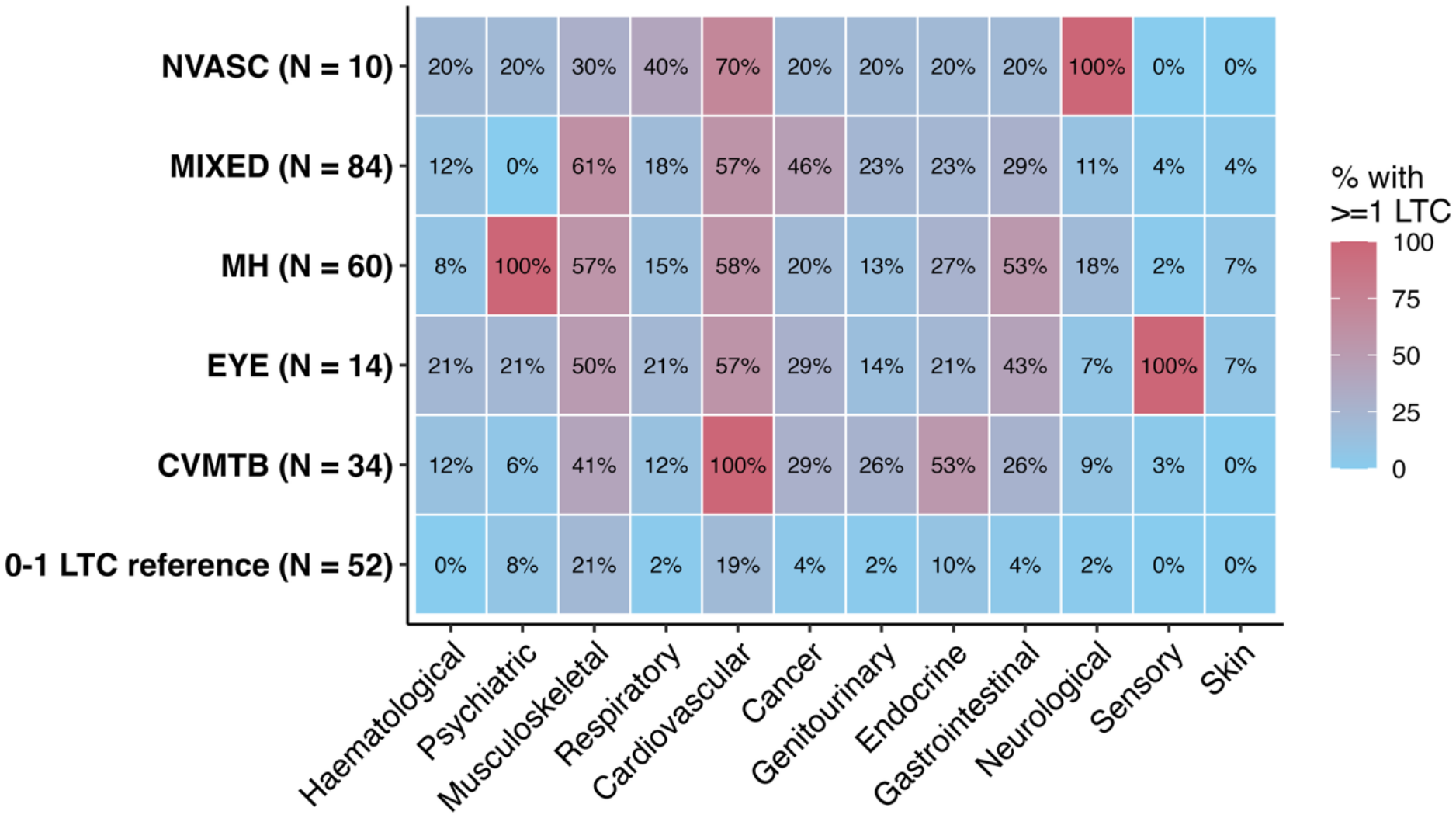
Mapping of OBHC patients onto the UKB-derived clusters. Each row is one cluster, and the percentages indicate the proportion of patients within that cluster with at least one LTC within each body system, represented as columns. NVASC, neurovascular; MH, mental health; CVMTB, cardiometabolic.

### 3.4 Associations between multimorbidity and clinical outcomes

#### 3.4.1 Overall LTC burden

After adjustment for age, sex, and education, each additional LTC was associated with a 15% higher odds of being in a higher frailty category (N=229; common OR 1.15, 95% CI 1.03– 1.29; p=0.013) and a 0.35-point higher PHQ-9 score (N=223; 95% CI 0.02–0.68; p=0.039). A positive association was also observed for ACE-III scores, although this did not reach statistical significance (N=225; β=0.81; 95% CI -0.02–1.64; p=0.055), and remained non-significant in sensitivity analyses. The proportional-odds assumption was not fully met for the CFS analysis; however, the LTC-count association was similar in a partial proportional-odds sensitivity model (common OR 1.16, 95% CI 1.04–1.30). Full sensitivity results are provided in Table B.2.

#### 3.4.2 Body system involvement

After correction for multiple comparisons across 12 body systems, musculoskeletal involvement was associated with a higher ACE-III score (adjusted mean difference 6.57 points, 95% CI 2.74–10.40; p_FDR_=0.010). This association was similar after excluding influential observations. No other body-system associations with ACE-III, CFS, or PHQ-9 remained significant after correction. Complete estimates and sensitivity analyses are reported in Table B.3.

#### 3.4.3 Multimorbidity clusters

Cluster membership was not significantly associated with ACE-III (HC3-robust omnibus F(5,216)=0.70, p=0.626) or PHQ-9 (HC3-robust omnibus F(5,214)=1.26, p=0.282). It was also not significantly associated with CFS in the proportional-odds model (likelihood-ratio χ^2^(5)=9.53, p=0.090). Although the proportional-odds assumption was not fully met, partial proportional-odds sensitivity analyses yielded similar results. No individual cluster differed significantly from the 0–1 LTC reference group after Holm correction (Table B.4). Full sensitivity analyses are presented in Table B.5.

## 4 Discussion

This study extends multimorbidity research into a memory clinic setting in two ways: first, we applied a population-derived clustering framework to describe co-occurring long-term conditions (LTCs) among patients attending the Oxford Brain Health Clinic (OBHC); and second, we examined how different representations of multimorbidity related to clinical presentation in the memory clinic context. Multimorbidity was common, affecting around four in five patients. The UK Biobank-derived clusters retained broad clinical coherence when applied to the OBHC sample, but LTC count, body-system involvement, and cluster membership showed weak or negligible cross-sectional associations with cognition, frailty, and depressive symptoms in this population.

### 4.1 Long-term conditions are common among patients attending the OBHC

Four in five OBHC patients had multimorbidity, defined as two or more LTCs. This is consistent with the high prevalence of multimorbidity reported in patients with dementia, although direct comparisons are difficult because estimates depend on how conditions are defined and ascertained.^13^ Arthritis and hypertension were the most frequently recorded conditions, consistent with their prevalence among older adults, including populations with dementia.^13^

Psychiatric LTC diagnoses accumulated more rapidly during OBHC patients’ 50s. This stepwise increase may partly reflect historical differences in the recognition and diagnosis of psychiatric conditions, since depression and anxiety are less commonly first diagnosed in midlife.^14,15^ Menopause may also contribute to increased psychiatric diagnoses,^16^ although the rise in our cohort was not driven by women (Figure C.1). Alternatively, midlife depression and anxiety are recognised dementia risk factors and may be prodromal symptoms.^17–20^ New or worsening presentations in midlife may therefore be more common in this memory clinic population, although our data cannot distinguish between these explanations.

Strokes and transient ischaemic attacks were less common in the OBHC sample than might be expected in similar populations. This may partly reflect referral pathways: patients with a stronger neurovascular history are more likely to be seen by neurology services than by a psychiatry-based service such as the OBHC.

### 4.2 Population-based clusters can describe multimorbidity patterns in memory clinic patients

Applying the UK Biobank clustering framework enabled us to assign OBHC patients to population-derived multimorbidity clusters. Similar silhouette values in OBHC and UK Biobank suggest that projection into the UK Biobank solution did not substantially reduce cluster coherence. The clusters also retained broad clinical meaning. Their labels reflected the overrepresented conditions while capturing combinations spanning body systems and disease mechanisms. In this respect, clustering complements LTC counts, which summarise overall burden, and body-system categories, which describe the domains affected.

Some LTCs were overrepresented in more than one cluster, and patients within each cluster varied in both their overall LTC burden and their specific combinations of comorbid conditions. Clusters therefore provide a useful summary of shared multimorbidity patterns but cannot capture the full complexity of individual health histories. Even so, our findings offer proof of principle that methods developed in large population cohorts can provide another perspective on multimorbidity patterns for individual memory clinic patients.

### 4.3 Associations with clinical measures were generally small

This study extends research focused on future dementia risk or cognitive performance alone by examining three dimensions of clinical presentation: cognition, frailty, and depressive symptoms. A higher LTC count was associated with greater frailty and slightly higher depressive symptom scores, although both associations were small. These findings are consistent with previous research in other populations.^21–23^ They also reinforce the notion that LTC count alone captures only part of what contributes to depressive symptoms and clinical frailty ratings in patients with memory problems.

Although substantial longitudinal evidence links multimorbidity to subsequent cognitive decline,^2,24–27^ we found no clear evidence of an association between LTC burden and cognitive performance at memory clinic presentation after adjustment for age, sex, and education. This suggests that while multimorbidity may contribute to cognitive decline over the lifespan, LTC burden may have limited value in explaining differences in cognitive performance among patients already presenting with memory problems. Differences in healthcare engagement, referral pathways, and the management of existing LTCs may partly account for the negligible association observed in this setting, although these potential explanations could not be evaluated in the present study.

We also found little evidence that individual body-system involvement or cluster membership was associated with cognition, frailty, or depressive symptoms. Only musculoskeletal involvement was associated with higher ACE-III scores after correction for multiple comparisons. Because musculoskeletal conditions were also the most prevalent, this association may partly reflect the greater statistical power to detect effects for this body system.

These findings differ from research linking particular multimorbidity patterns to future dementia risk,^3–5^ reinforcing that associations with dementia incidence over time do not necessarily translate into differences in clinical measures among people already referred to memory services. In this population, diagnosis-based measures may explain relatively little of the variation in clinical presentation at the initial assessment.

Together, these findings speak to the views expressed in our patient and public involvement discussions. Our contributors saw LTC count as a useful starting point, while emphasising the value of capturing the types and combinations of conditions. At the same time, they highlighted how recorded diagnoses do not fully represent the aspects of multimorbidity that matter most to patients. Symptom severity, day-to-day impact, medication burden, and how well conditions are controlled may provide important information alongside recorded diagnoses. This may help explain the weakness of the associations we observed and supports calls for a more person-centred approach to multimorbidity research.^28–30^

### 4.4 Limitations and future directions

Several limitations should be considered. Although the integration of the OBHC within the clinical pathway minimises barriers to research participation and supports the representativeness of the local memory clinic population, the limited diversity of the cohort may restrict the wider generalisability of our findings. Further work in more diverse memory clinic populations is therefore warranted. Moreover, some body-system groups and multimorbidity clusters had low membership, limiting the precision of estimates and the ability to detect associations. The analyses relied on diagnoses recorded in clinical records; for some conditions, no date was available to establish whether the condition was present before the OBHC assessment. Differences in record availability and ascertainment may also have affected which conditions were identified. Finally, these analyses describe cross-sectional associations at clinic entry and cannot establish how multimorbidity relates to subsequent outcomes.

Future studies could incorporate LTC severity, duration, symptoms, treatment status, and impact on daily life, and longitudinal studies could establish whether these factors predict later outcomes. Further validation of population-derived clusters in other memory-service cohorts could establish how consistently they describe clinical populations and whether they help characterise outcomes that matter to patients, including quality of life, independence, and support needs.

In conclusion, this study shows that a population-derived clustering framework can be applied to describe multimorbidity patterns in a memory clinic sample. Multimorbidity was highly prevalent, but diagnosis-based burden and patterns showed weak or negligible cross-sectional associations with cognitive performance, frailty, and depressive symptoms at the point of clinic entry. Understanding patients’ health needs in this context may require information about how their conditions are experienced and treated, alongside their diagnostic histories.

## Data Availability

The memory clinic data used in this study are available to approved researchers upon request to the Oxford Brain Health Clinic (OBHC, https://www.psych.ox.ac.uk/research/research-groups/translational-neuroimaging-group/team/oxford-brain-health-clinic), subject to an application process, review by the OBHC Data Access Group, and completion of the relevant data sharing agreement. The UK Biobank data used in this study are available from the UK Biobank (https://www.ukbiobank.ac.uk/enable-your-research/apply-for-access). As restrictions apply to the availability of these data, which were used under licence for the current study, the authors cannot publicly share this data. The use of data from the UK Biobank was approved by the UK Biobank Access Committee (Project No. 95758). The code for this project will be publicly available at https://github.com/graciegillis/OBHC_multimorbidity upon publication of the manuscript.

## 6 Acknowledgements

Acknowledgements: We are grateful to the OBHC patients and UK Biobank participants who contributed their data to make this research possible. We also thank Raihaan Patel and the full Oxford Brain Health Clinic team (see https://www.psych.ox.ac.uk/research/research-groups/translational-neuroimaging-group/team/oxford-brain-health-clinic/bhc-acknowledgements/view).

## AI use statement

During manuscript preparation, the first author used ChatGPT Edu (OpenAI) to assist with language editing and the development and refinement of R code for statistical analyses and figure generation. All AI-assisted code and outputs were reviewed and verified by the first author, and all authors reviewed and take full responsibility for the final manuscript.

## Highlights

- Multimorbidity affected 80% of memory clinic patients.
- UK Biobank-derived clusters characterised patients’ multimorbidity patterns.
- LTC count was weakly linked to frailty and depressive symptoms, less so to cognition.
- Body systems and clusters showed limited associations with clinical measures.
- Recorded diagnoses alone may miss multimorbidity’s impact on patients’ experience.

## Research in Context

1. Systematic review: The authors reviewed the literature using traditional (e.g., PubMed) sources, conference abstracts, and presentations. Although multimorbidity prevalence and patterns in memory clinic populations remain relatively underexplored, several population-based studies have examined multimorbidity in relation to dementia risk. Relevant studies are cited in the manuscript.
2. Interpretation: Multimorbidity was highly prevalent and variable among memory clinic patients. We demonstrate a framework for extending population-derived multimorbidity patterns to a clinical setting. However, recorded LTC burden, body-system involvement, and multimorbidity patterns showed weak or negligible associations with cognitive, physical, and emotional health within a memory clinic population.
3. Future directions: In line with lived experience priorities, future studies should assess whether medications, treatment status, symptom burden, and other measures better capture patients’ experience of multimorbidity than recorded diagnoses alone. They should also examine outcomes that reflect patients’ daily lives, including independence and quality of life.

