## Appendices for "More than Memory: Characterising Long-Term Health Conditions in the Oxford Brain Health Clinic"

#### Appendix A. Long-term condition ascertainment and harmonisation

*Table A.1: LTCs and LTC classes in the original OBHC extraction framework. Free-text comments were added for LTCs categorised as “other.” LVD, left ventricular dysfunction; COPD, chronic obstructive pulmonary disease; COVID, coronavirus disease 2019; GORD, gastro-oesophageal reflux disease; TIA, transient ischaemic attack.*

| Body system | Long-term conditions (LTCs) |
| --- | --- |
| Cardiovascular | Hypertension, Cardiovascular Disease, Atrial Fibrillation, Other Arrhythmia, Hypertrophic LVD, Cancer, Other |
| Respiratory | Asthma, COPD, COVID, Cancer, Other |
| Gastrointestinal | Constipation, Diverticular disease, GORD, Gastritis, Ulcers, Liver disease, Irritable bowel syndrome, Inflammatory bowel disease, Cancer, Other |
| Neurological | Stroke, Migraine, TIA, Epilepsy/Seizure disorder, Multiple Sclerosis, Traumatic brain injury, Cancer, Other |
| Psychiatric | Bipolar affective disorder, Schizophrenia, Depression, Anxiety, Other |
| Endocrine | Diabetes, Thyroid disease, Cancer, Other |
| Musculoskeletal | Osteoarthritis, Rheumatoid arthritis, Other |
| Genitourinary | Kidney disease, Prolapse, Cancer, Other |
| Skin | Cancer, Other |
| Haematological | Cancer, Other |

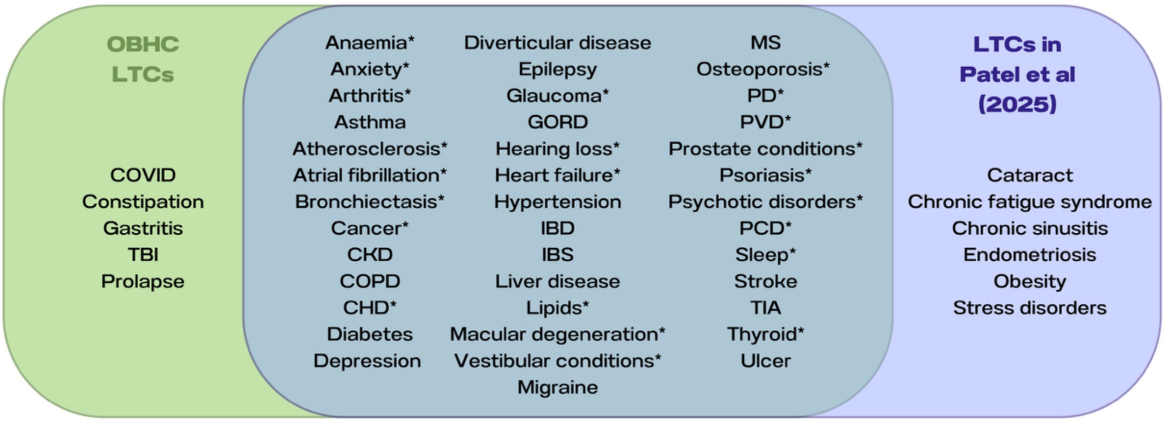



*Figure A.1: Overlap between the OBHC and UKB LTC lists, with asterisks indicating the LTCs that required alignment (details in Table A.2). TBI, traumatic brain injury; CKD, chronic kidney disorder; COPD, chronic obstructive pulmonary disease;*

*CHD, coronary heart disease; GORD, gastro-oesophageal reflux disease; IBD, inflammatory bowel disease; IBS, irritable bowel syndrome; MS, multiple sclerosis; PD, Parkinson’s disease; PVD, peripheral vascular disease; PCD, primary ciliary dyskinesia; TIA, transient ischaemic attack.*

*Table A.2: Harmonisation procedures and free-text search terms. When LTCs were extracted from free text, the listed search terms (including any misspellings) were chosen by consulting the UKB code lists and OBHC free-text comments for missing records. CHD, coronary heart disease; PD, Parkinson’s disease; PVD, peripheral vascular disease; PCD, primary ciliary dyskinesia.*

| LTC | Pre-processing for alignment | Free-text search terms |
| --- | --- | --- |
| Anaemia | OBHC: extracted from free-text | anaemia |
| Anxiety | OBHC: coded anxiety and added extractions from free-text (panic disorders) | panic |
| Arthritis | OBHC: merged osteoarthritis and rheumatoid arthritis; extracted other arthritis from free-text | arthritis |
| Atherosclerosis | OBHC: extracted from free-text | arterio*, athero*, peripheral arterial; carotid artery |
| Atrial fibrillation | OBHC: added other arrhythmias, excluding tachycardia, bradycardia, and angina | |
| Bronchiectasis | OBHC: extracted from free-text | bronchiectasis |
| Cancer | OBHC: merged all cancers | |
| CHD | OBHC: extracted from free-text | coronary, angina, myocardial, ischaemic, ischemic attack, acute MI |
| Glaucoma | OBHC: extracted from free-text | glaucoma |
| Hearing loss | OBHC: extracted from free-text<br>UKB: considered reducing to only sensorineural hearing loss (ICD-10 H90), but have decided to keep all types | hearing |
| Heart failure | OBHC: coded hypertrophic LVD and added extractions from free-text | congestive, cardiomegaly, heart failure, faluire |
| Lipids | OBHC: extracted from free-text | lipid, hyperchol*, cholesterol |
| Macular degeneration | OBHC: extracted from free-text | macular |
| Vestibular conditions | OBHC: extracted from free-text<br>UKB: expanded from Ménière disease (H81.0) to include other vestibular disorders (H81) | vertigo |
| Osteoporosis | OBHC: extracted from free-text | osteoporosis |

| | | |
|---|---|---|
| PD | OBHC: extracted from free-text | Parkinson, PD |
| PVD | OBHC: extracted from free-text | peripheral vasc*, DVT, deep vein thrombosis |
| Prostate conditions | OBHC: extracted from free-text | prostate |
| Psychotic disorders | OBHC: merged schizophrenia and bipolar disorder | |
| Psoriasis | OBHC: extracted from free-text | psori*, eczema, dermatitis |
| PCD | OBHC: extracted from free-text | pulmonary, embolism |
| Sleep | OBHC: extracted from free-text | apnea, insomnia |
| Thyroid | OBHC: thyroid disease excluding parathyroid conditions | |

*Table A.3: Final harmonised 40 LTCs across 12 body systems. COPD, chronic obstructive pulmonary disease; PCD, primary ciliary dyskinesia; PVD, peripheral vascular disease; IBS, irritable bowel syndrome; GORD, gastro-oesophageal reflux disease; IBD, inflammatory bowel disease; TIA, transient ischaemic attack; PD, Parkinson’s disease; MS, multiple sclerosis.*

| **Body system** | **LTCs** |
|---|---|
| Haematological | Anaemia |
| Psychiatric | Depression, anxiety, psychosis |
| Musculoskeletal | Arthritis, osteoporosis |
| Respiratory | Asthma, COPD, PCD, bronchiectasis |
| Cardiovascular | Hypertension, atrial fibrillation, coronary heart disease, heart failure, PVD, atherosclerosis |
| Sensory | Glaucoma, vestibular disorders, hearing loss, macular degeneration |
| Genitourinary | Chronic kidney disease, prostate |
| Endocrine | Diabetes, thyroid diseases, lipid disorders |
| Gastrointestinal | Diverticular disease, IBS, GORD, ulcer, liver disease, IBD |
| Neurological | Migraine, TIA, stroke, sleep, epilepsy, PD, MS |
| Skin | Psoriasis/eczema |
| Cancer | Cancer |

### Appendix B. Model diagnostics and sensitivity analyses

*Table B.1: Overview of model diagnostics and sensitivity analyses. Cook’s distance >4/n defined potentially influential observations; these were excluded only in sensitivity analyses. CFS, Clinical Frailty Scale.*

| **Outcome** | **Primary model** | **Analysis type** | **Multimorbidity representation** | | |
| --- | --- | --- | --- | --- | --- |
| | | | **LTC count** | **Body system involvement** | **Cluster** |
| ACE-III | Linear regression with HC3-robust inference | Diagnostics | Residual-fitted and Q-Q plots; influential observations (Cook’s distance); multicollinearity; linearity; heteroskedasticity | Residual-fitted and Q-Q plots; group sizes; influential observations (Cook’s distance); heteroskedasticity; rank deficiency | Residual-fitted plot; influential observations (Cook’s distance); multicollinearity; linearity; heteroskedasticity |
| | | Sensitivity analyses | Excluding influential observations; adding quadratic term for age | Excluding influential observations | Excluding influential observations |
| Frailty | Ordinal regression (with scaled continuous predictors) | Diagnostics | Proportional-odds test (likelihood ratio test); group sizes; multicollinearity | Proportional-odds tests (likelihood ratio tests); group sizes; multicollinearity | Group sizes; convergence and model condition number |
| | | Sensitivity analyses | Partial proportional-odds model allowing age to vary across CFS levels; combining CFS 6 and 7 | Partial proportional-odds models allowing age to vary across CFS levels | Partial proportional-odds model allowing age to vary across CFS levels; combining CFS 6 and 7 |
| PHQ-9 | Linear regression with HC3-robust inference | Diagnostics | Residual-fitted and Q-Q plots; influential observations (Cook’s distance); multicollinearity; linearity; heteroskedasticity; distribution of PHQ-9 scores | Residual-fitted and Q-Q plots; group sizes; influential observations (Cook’s distance); heteroskedasticity; rank deficiency | Group sizes; influential observations (Cook’s distance); multicollinearity; linearity; heteroskedasticity; distribution of PHQ-9 scores |
| | | Sensitivity analyses | Excluding influential observations; negative binomial model | Excluding influential observations; negative binomial models | Excluding influential observations; negative binomial model |

*Table B.2: LTC count sensitivity analyses results, with significant associations in bold. The partial proportional-odds model allowed the age effect to vary across Clinical Frailty Scale (CFS) levels. OR, odds ratio; IRR, incidence rate ratio.*

| Outcome | Sensitivity analysis | N | Estimate | 95% CI | p |
| --- | --- | --- | --- | --- | --- |
| ACE-III | Excluding influential observations | 214 | β=0.811 | -0.050 – 1.672 | 0.065 |
| ACE-III | Adding quadratic age term | 225 | β=0.713 | -0.114 – 1.540 | 0.091 |
| Frailty | Partial proportional-odds model | 229 | **Common OR=1.16** | **1.04 – 1.30** | **0.007** |
| Frailty | Combining CFS categories 6 and 7 | 229 | **Common OR=1.15** | **1.03 – 1.29** | **0.013** |
| PHQ-9 | Excluding influential observations | 213 | **β=0.375** | **0.041 – 0.709** | **0.028** |
| PHQ-9 | Negative-binomial model | 223 | **IRR=1.074** | **1.005 – 1.150** | **0.037** |

*Table B.3: Body system primary and sensitivity analyses results, with significant associations after correction for multiple comparisons in bold. Partial proportional-odds models allowed the age effect to vary across Clinical Frailty Scale (CFS) levels. For the ACE-III sensitivity analyses excluding influential observations, the confidence interval and inference were not estimable for the “Skin” body system due to high leverage observations. CI, confidence interval; $p_{FDR}$, p-value after Benjamini-Hochberg false discovery rate correction.*

| Outcome; analysis | N | Body system | Estimate | 95% CI | $p_{FDR}$ |
| --- | --- | --- | --- | --- | --- |
| ACE-III; primary analyses | 225 | Haematological | β=2.65 | -3.65 – 8.95 | 0.544 |
| | | Psychiatric | β=-2.11 | -6.76 – 2.54 | 0.544 |
| | | **Musculoskeletal** | **β=6.57** | **2.74 – 10.40** | **0.010** |
| | | Respiratory | β=3.84 | -0.97 – 8.65 | 0.459 |
| | | Cardiovascular | β=-0.11 | -4.03 – 3.81 | 0.958 |
| | | Cancer | β=4.29 | 0.32 – 8.26 | 0.207 |
| | | Genitourinary | β=3.84 | -1.44 – 9.11 | 0.459 |
| | | Endocrine | β=-0.56 | -4.78 – 3.66 | 0.866 |
| | | Gastrointestinal | β=2.01 | -2.14 – 6.16 | 0.544 |
| | | Neurological | β=-2.77 | -10.31 – 4.77 | 0.563 |
| | | Sensory | β=3.08 | -2.99 – 9.15 | 0.544 |
| | | Skin | β=-9.53 | -24.13 – 5.07 | 0.479 |
| ACE-III; excluding influential observations | 215 | Haematological | β=3.90 | 0.01 – 7.78 | 0.136 |
| | 213 | Psychiatric | β=-1.05 | -4.68 – 2.57 | 0.650 |
| | 213 | **Musculoskeletal** | **β=6.27** | **3.00 – 9.53** | **0.002** |

| | | | | | |
|---|---|---|---|---|---|
| | 214 | Respiratory | β=2.34 | -1.88 – 6.55 | 0.469 |
| | 215 | Cardiovascular | β=-0.91 | -4.25 – 2.43 | 0.650 |
| | 215 | **Cancer** | **β=5.92** | **2.75 – 9.09** | **0.002** |
| | 217 | **Genitourinary** | **β=5.41** | **2.18 – 8.65** | **0.004** |
| | 213 | Endocrine | β=-0.56 | -4.09 – 2.97 | 0.754 |
| | 216 | Gastrointestinal | β=1.88 | -1.68 – 5.44 | 0.469 |
| | 209 | Neurological | β=-2.48 | -7.92 – 2.97 | 0.511 |
| | 215 | Sensory | β=3.29 | -2.47 – 9.05 | 0.469 |
| | 212 | Skin | β=-8.77 | NA | NA |
| Frailty; primary analyses | 229 | Haematological | Common OR=2.45 | 1.09 – 5.50 | 0.192 |
| | | Psychiatric | Common OR=1.71 | 1.00 – 2.93 | 0.192 |
| | | Musculoskeletal | Common OR=0.82 | 0.51 – 1.33 | 0.509 |
| | | Respiratory | Common OR=2.14 | 1.05 – 4.37 | 0.192 |
| | | Cardiovascular | Common OR=1.54 | 0.95 – 2.50 | 0.192 |
| | | Cancer | Common OR=0.70 | 0.41 – 1.19 | 0.288 |
| | | Genitourinary | Common OR=1.04 | 0.56 – 1.96 | 0.896 |
| | | Endocrine | Common OR=1.57 | 0.92 – 2.67 | 0.192 |
| | | Gastrointestinal | Common OR=0.75 | 0.45 – 1.27 | 0.384 |
| | | Neurological | Common OR=1.78 | 0.91 – 3.47 | 0.192 |
| | | Sensory | Common OR=1.15 | 0.50 – 2.65 | 0.810 |
| | | Skin | Common OR=2.83 | 0.68 – 11.68 | 0.259 |
| Frailty; partial proportional-odds models | 229 | Haematological | Common OR=2.64 | 1.17 – 5.96 | 0.163 |
| | | Psychiatric | Common OR=1.74 | 1.01 – 3.00 | 0.163 |
| | | Musculoskeletal | Common OR=0.81 | 0.51 – 1.31 | 0.479 |
| | | Respiratory | Common OR=2.18 | 1.06 – 4.47 | 0.163 |
| | | Cardiovascular | Common OR=1.61 | 0.99 – 2.60 | 0.163 |
| | | Cancer | Common OR=0.73 | 0.43 – 1.24 | 0.370 |
| | | Genitourinary | Common OR=1.07 | 0.57 – 2.00 | 0.833 |
| | | Endocrine | Common OR=1.61 | 0.95 – 2.74 | 0.185 |

| | | | | | |
|---|---|---|---|---|---|
| | | Gastrointestinal | Common OR=0.78 | 0.47 – 1.32 | 0.479 |
| | | Neurological | Common OR=1.77 | 0.91 – 3.45 | 0.185 |
| | | Sensory | Common OR=1.18 | 0.51 – 2.69 | 0.767 |
| | | Skin | Common OR=2.74 | 0.67 – 11.23 | 0.277 |
| PHQ-9; primary analyses | 223 | Haematological | β=1.52 | -0.69 – 3.73 | 0.596 |
| | | Psychiatric | β=2.23 | 0.54 – 3.93 | 0.122 |
| | | Musculoskeletal | β=0.08 | -1.29 – 1.46 | 0.986 |
| | | Respiratory | β=2.10 | -0.09 – 4.29 | 0.360 |
| | | Cardiovascular | β=0.35 | -0.98 – 1.69 | 0.842 |
| | | Cancer | β=0.28 | -1.14 – 1.69 | 0.842 |
| | | Genitourinary | β=-0.56 | -1.85 – 0.73 | 0.774 |
| | | Endocrine | β=1.03 | -0.55 – 2.62 | 0.596 |
| | | Gastrointestinal | β=0.60 | -0.97 – 2.17 | 0.774 |
| | | Neurological | β=0.39 | -1.42 – 2.19 | 0.842 |
| | | Sensory | β=-0.01 | -2.23 – 2.21 | 0.993 |
| | | Skin | β=2.57 | -1.99 – 7.14 | 0.642 |
| PHQ-9; excluding influential observations | 211 | Haematological | β=1.33 | -0.27 – 2.93 | 0.446 |
| | 211 | Psychiatric | β=1.15 | -0.27 – 2.57 | 0.446 |
| | 211 | Musculoskeletal | β=0.23 | -0.89 – 1.34 | 0.946 |
| | 208 | Respiratory | β=2.10 | 0.28 – 3.91 | 0.284 |
| | 212 | Cardiovascular | β=0.43 | -0.65 – 1.51 | 0.871 |
| | 211 | Cancer | β=-0.09 | -1.25 – 1.07 | 0.946 |
| | 211 | Genitourinary | β=-0.58 | -1.69 – 0.53 | 0.871 |
| | 211 | Endocrine | β=0.49 | -0.75 – 1.73 | 0.871 |
| | 211 | Gastrointestinal | β=0.04 | -1.20 – 1.28 | 0.946 |
| | 209 | Neurological | β=-0.39 | -1.82 – 1.04 | 0.946 |
| | 211 | Sensory | β=-0.15 | -1.66 – 1.35 | 0.946 |
| | 208 | Skin | β=0.84 | -16.12 – 17.80 | 0.946 |
| | 223 | Haematological | IRR=1.42 | 0.88 – 2.29 | 0.445 |

| | | | | | |
|---|---|---|---|---|---|
| PHQ-9; negative binomial models | | Psychiatric | IRR=1.43 | 1.05 – 1.95 | 0.244 |
| | | Musculoskeletal | IRR=1.04 | 0.78 – 1.38 | 0.915 |
| | | Respiratory | IRR=1.52 | 1.02 – 2.27 | 0.244 |
| | | Cardiovascular | IRR=1.10 | 0.82 – 1.47 | 0.805 |
| | | Cancer | IRR=1.05 | 0.76 – 1.44 | 0.915 |
| | | Genitourinary | IRR=0.87 | 0.59 – 1.27 | 0.787 |
| | | Endocrine | IRR=1.28 | 0.93 – 1.75 | 0.445 |
| | | Gastrointestinal | IRR=1.17 | 0.86 – 1.59 | 0.652 |
| | | Neurological | IRR=1.04 | 0.70 – 1.56 | 0.915 |
| | | Sensory | IRR=1.02 | 0.61 – 1.73 | 0.934 |
| | | Skin | IRR=1.49 | 0.68 – 3.24 | 0.652 |

*Table B.4: Cluster-wise contrast results from primary multimorbidity cluster analyses. The 0–1 LTC group (N=52) is the reference for all comparisons. Contrast p-values are corrected for multiple comparisons within outcome with Holm correction. CI, confidence interval; $p_{Holm}$, p-value after Holm correction; CVMTB, cardiometabolic; MH, mental health; NVASC, neurovascular.*

| Outcome | Cluster vs reference | Estimate | 95% CI | t | $p_{Holm}$ |
| --- | --- | --- | --- | --- | --- |
| ACE-III | CVMTB - (0–1 LTC reference) | Adjusted mean difference=2.00 | -4.95 – 8.95 | 0.57 | 1 |
| | EYE - (0–1 LTC reference) | Adjusted mean difference=5.33 | -3.37 – 14.03 | 1.21 | 0.914 |
| | MH - (0–1 LTC reference) | Adjusted mean difference=1.54 | -4.96 – 8.04 | 0.47 | 1 |
| | MIXED - (0–1 LTC reference) | Adjusted mean difference=4.52 | -1.25 – 10.28 | 1.54 | 0.62 |
| | NVASC - (0–1 LTC reference) | Adjusted mean difference=2.75 | -14.27 – 19.76 | 0.32 | 1 |
| Frailty | CVMTB - (0–1 LTC reference) | OR=1.14 | 0.37 – 3.55 | NA | 0.854 |
| | EYE - (0–1 LTC reference) | OR=2.02 | 0.49 – 8.30 | NA | 0.793 |
| | MH - (0–1 LTC reference) | OR=1.50 | 0.58 – 3.85 | NA | 0.804 |
| | MIXED - (0–1 LTC reference) | OR=0.76 | 0.32 – 1.84 | NA | 0.854 |
| | NVASC - (0–1 LTC reference) | OR=3.15 | 0.64 – 15.58 | NA | 0.323 |
| PHQ-9 | CVMTB - (0–1 LTC reference) | Adjusted mean difference=0.76 | -1.44 – 2.96 | 0.68 | 1 |
| | EYE - (0–1 LTC reference) | Adjusted mean difference=1.05 | -2.26 – 4.36 | 0.63 | 1 |
| | MH - (0–1 LTC reference) | Adjusted mean difference=2.01 | -0.36 – 4.39 | 1.67 | 0.48 |
| | MIXED - (0–1 LTC reference) | Adjusted mean difference=-0.23 | -2.08 – 1.62 | -0.24 | 1 |
| | NVASC - (0–1 LTC reference) | Adjusted mean difference=0.83 | -3.53 – 5.18 | 0.37 | 1 |

*Table B.5: Omnibus results from multimorbidity cluster sensitivity analyses. df, degrees of freedom; CFS, Clinical Frailty Scale, LR, likelihood ratio.*

| **Outcome** | **Sensitivity analysis** | **df** | **Estimate** | **p** |
| --- | --- | --- | --- | --- |
| ACE-III | Excluding influential observations | 5, 202 | F=0.46 | 0.808 |
| Frailty | Partial proportional-odds model | 5 | LR=9.66 | 0.085 |
| Frailty | Combining CFS categories 6 and 7 | 5 | LR=9.73 | 0.083 |
| PHQ-9 | Excluding influential observations | 5, 198 | F=1.22 | 0.303 |
| PHQ-9 | Negative-binomial model | 5 | LR=5.64 | 0.342 |

### Appendix C. Additional descriptive results

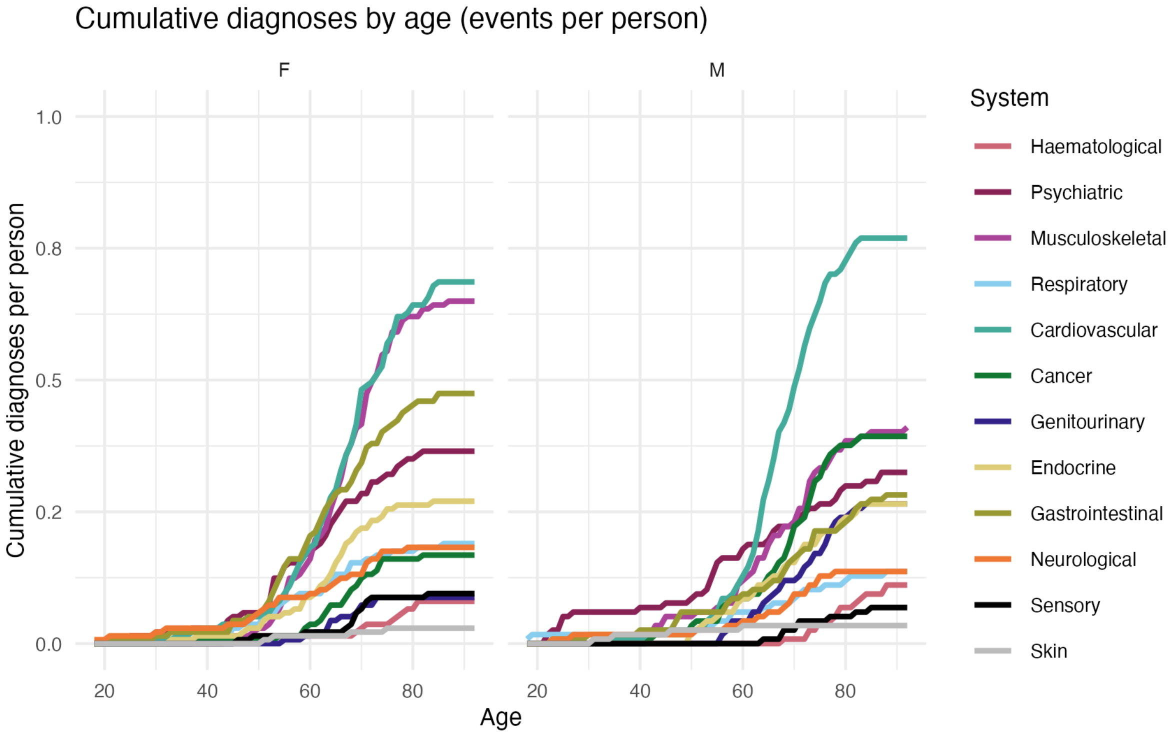


*Figure C.1: Cumulative LTC diagnoses stratified by sex, grouped by body system, and normalised per person. Left: LTC accumulation in OBHC female patients (N=137). Right: LTC accumulation in OBHC male patients (N=117).*

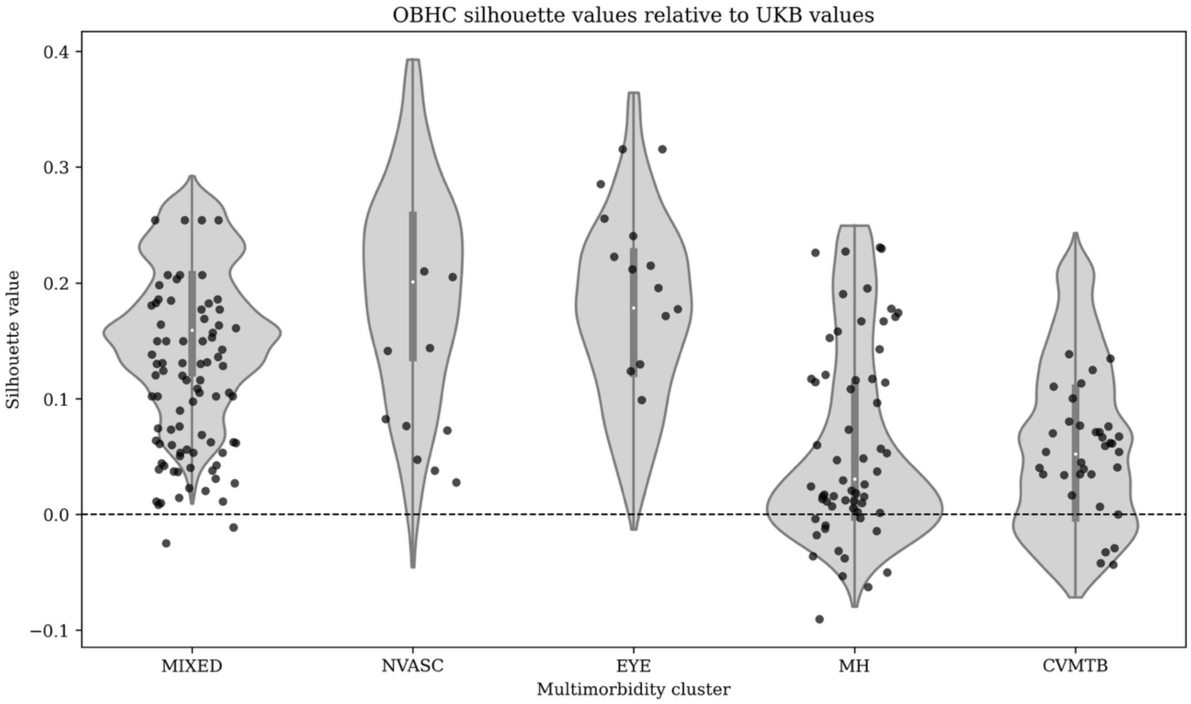


*Figure C.2: Comparison of silhouette values for individual OBHC patients (black dots) to the original UKB values (violin plot). MH, mental health; CVMTB, cardiometabolic; NVASC, neurovascular.*

*Table C.1: OBHC demographics and clinical characteristics by multimorbidity cluster. CVMTB, cardiometabolic; MH, mental health; NVASC, neurovascular; SD, standard deviation; CFS, Clinical Frailty Scale.*

| **Characteristic** | **Total (N=254)** | **0–1 LTCs (N=52)** | **Multimorbidity clusters** | | | | |
| --- | --- | --- | --- | --- | --- | --- | --- |
| | | | **CVMTB (N=34)** | **EYE (N=14)** | **MH (N=60)** | **MIXED (N=84)** | **NVASC (N=10)** |
| **Age, Years (SD)** | 77.8 (6.0) | 76.0 (6.4) | 79.5 (4.5) | 77.6 (5.4) | 76.5 (5.4) | 79.0 (6.5) | 80.8 (4.8) |
| **Female, N (%)** | 137 (53.9%) | 29 (55.8%) | 14 (41.2%) | 9 (64.3%) | 37 (61.7%) | 42 (50.6%) | 6 (60.0%) |
| **Education, Years (SD)** | 13.4 (3.6) [N=231] | 13.4 (2.7) [N=47] | 14.8 (4.1) [N=29] | 12.8 (2.6) [N=13] | 12.8 (3.1) [N=54] | 13.5 (4.0) [N=80] | 12.2 (5.5) [N=8] |
| **ACE-III, 0–100 (SD)** | 74.9 (16.6) [N=243] | 73.1 (18.1) [N=51] | 73.1 (17.7) [N=33] | 77.2 (13.7) [N=13] | 74.0 (15.2) [N=56] | 77.0 (16.7) [N=82] | 74.0 (16.7) [N=8] |
| **CFS, 1–9 (SD)** | 2.9 (1.3) [N=252] | 2.7 (1.1) [N=52] | 3.1 (1.3) [N=34] | 3.4 (1.2) [N=14] | 3.0 (1.1) [N=58] | 2.8 (1.5) [N=84] | 3.3 (1.3) [N=10] |
| **PHQ-9 Score, 0–27 (SD)** | 5.2 (5.3) [N=245] | 4.6 (5.5) [N=51] | 5.3 (5.2) [N=34] | 5.4 (4.8) [N=13] | 6.9 (6.4) [N=56] | 4.2 (4.3) [N=81] | 5.1 (4.6) [N=10] |
| **Diagnosis, N (%)** | | | | | | | |
| *Dementia* | 114 (50.0%) [N=228] | 27 (56.2%) [N=48] | 15 (50.0%) [N=30] | 6 (50.0%) [N=12] | 26 (49.1%) [N=53] | 35 (46.7%) [N=75] | 5 (50.0%) [N=10] |
| *MCI* | 53 (23.2%) [N=228] | 9 (18.8%) [N=48] | 4 (13.3%) [N=30] | 2 (16.7%) [N=12] | 15 (28.3%) [N=53] | 19 (25.3%) [N=75] | 4 (40.0%) [N=10] |
| *No DRD* | 61 (26.8%) [N=228] | 12 (25.0%) [N=48] | 11 (36.7%) [N=30] | 4 (33.3%) [N=12] | 12 (22.6%) [N=53] | 21 (28.0%) [N=75] | 1 (10.0%) [N=10] |
| **BMI (SD)** | 25.4 (4.6) [N=232] | 24.5 (3.4) [N=46] | 27.1 (4.2) [N=32] | 23.6 (3.4) [N=12] | 26.0 (5.4) [N=53] | 25.5 (4.8) [N=79] | 23.2 (4.3) [N=10] |
| **APOE ε4 Status, N (%)** | | | | | | | |
| *Non-Carrier* | 85 (52.1%) | 15 (44.1%) | 16 (61.5%) | 5 (55.6%) | 17 (48.6%) | 29 (52.7%) | 3 (75.0%) |
| *Carrier* | 78 (47.9%) | 19 (55.9%) | 10 (38.5%) | 4 (44.4%) | 18 (51.4%) | 26 (47.3%) | 1 (25.0%) |
